# Optimizing Myocardial FDG-PET for Inflammation Imaging in Hospitalized Patients

**DOI:** 10.64898/2026.12.07.26369903

**Authors:** Mahesh K. Vidula, Julia R. Cohen, Ryan Singer, Alex B. Lu, Tejas Bhogale, Olusegun Sobanjo, Chidiogo Orizu, Omar Ani, Senthil Selvaraj, Paco E. Bravo

## Abstract

**Background:** Reliable [18F] fluorodeoxyglucose (FDG) PET assessment of myocardial inflammation requires suppression of physiologic myocardial glucose utilization. Hospitalized patients may be particularly vulnerable to incomplete suppression. We evaluated the associations of ketogenic diet (KD) duration and beta-hydroxybutyrate (BHB) with myocardial FDG suppression in hospitalized patients and compared inpatients with an outpatient reference cohort.

**Methods:** We retrospectively analyzed 361 unique hospitalized patients undergoing cardiac FDG-PET from 2015 through September 2026 using the first inpatient scan per patient. Patients were grouped by documented KD duration (1 day, n=172; ≥2 days, n=189). Incomplete suppression was defined as diffuse or non-specific myocardial FDG uptake. Point-of-care BHB was measured immediately before FDG administration; central-laboratory BHB values obtained early the morning of PET and the morning prior were also analyzed. A comparison cohort included 309 outpatients with KD 2+ days, no SGLT2 inhibitor use, and POC BHB measurements.

**Results:** Incomplete suppression was lower after ≥2 days versus 1 day of KD (8.5% vs 16.9%; P=0.017) and declined progressively across 1-day, 2-day, and ≥3-day preparation (16.9%, 11.1%, and 7.1%; P=0.040). POC BHB was lower in patients with incomplete versus adequate suppression (0.35 [0.10–0.62] vs 1.00 [0.60–1.60] mmol/L; P<0.001) and showed the strongest discrimination among the ketone measures evaluated (AUC, 0.814; 95% CI, 0.687–0.923). Among patients prepared for ≥2 days, inpatients had higher POC BHB than outpatients (1.0 [0.5–1.6] vs 0.5 [0.3–0.9] mmol/L; P<0.0001), yet incomplete suppression was similar (8.4% vs 7.4%; P=0.710). After adjustment for POC BHB and KD duration, inpatient status was associated with higher odds of incomplete suppression (OR, 2.63; 95% CI, 1.18–5.86; P=0.018).

**Conclusions:** Multi-day standardized ketogenic preparation and higher POC BHB were associated with lower rates of incomplete myocardial FDG suppression in hospitalized patients. Inpatients prepared for ≥2 days achieved suppression rates comparable with outpatients, supporting the feasibility of high-quality inpatient inflammation imaging.

**CLINICAL PERSPECTIVE:** In hospitalized patients undergoing cardiac FDG-PET for myocardial inflammation, ketogenic preparation lasting ≥2 days was associated with lower rates of incomplete myocardial suppression than 1-day preparation. Point-of-care beta-hydroxybutyrate (BHB) measured immediately before FDG administration provides a complementary marker of preparation adequacy. After extended preparation, inpatients achieved twice the median BHB concentration of outpatients, with comparable rates of incomplete myocardial suppression. However, at comparable BHB concentrations, inpatients had lower predicted probabilities of adequate suppression, suggesting that greater endogenous ketosis may be necessary in this population. Additional multicenter studies are needed to validate ketogenic preparation duration and BHB thresholds and determine whether incorporating these measures into inpatient workflows improves diagnostic accuracy.

**Graphic Abstract:** *Optimizing Myocardial FDG Suppression in Hospitalized Patients:* **Left**: Incomplete myocardial suppression decreased with longer ketogenic diet preparation, from 16.9% after 1 day to 11.1% after 2 days and 7.1% after ≥3 days. **Middle**: Higher point-of-care BHB measured immediately before FDG administration was associated with lower rates of incomplete suppression: 21.7% at ≤0.5 mmol/L, 6.1% at >0.5–1.0 mmol/L, and 2.4% at >1.0 mmol/L. **Right**: With ketogenic preparation lasting ≥2 days, inpatients achieved approximately twice the median BHB concentration of outpatients, with comparable rates of incomplete suppression (8.4% vs. 7.4%). Incomplete suppression was defined as diffuse or nonspecific myocardial FDG uptake. BHB = beta-hydroxybutyrate; FDG = fluorodeoxyglucose; IQR = interquartile range; KD = ketogenic diet; POC = point-of-care.

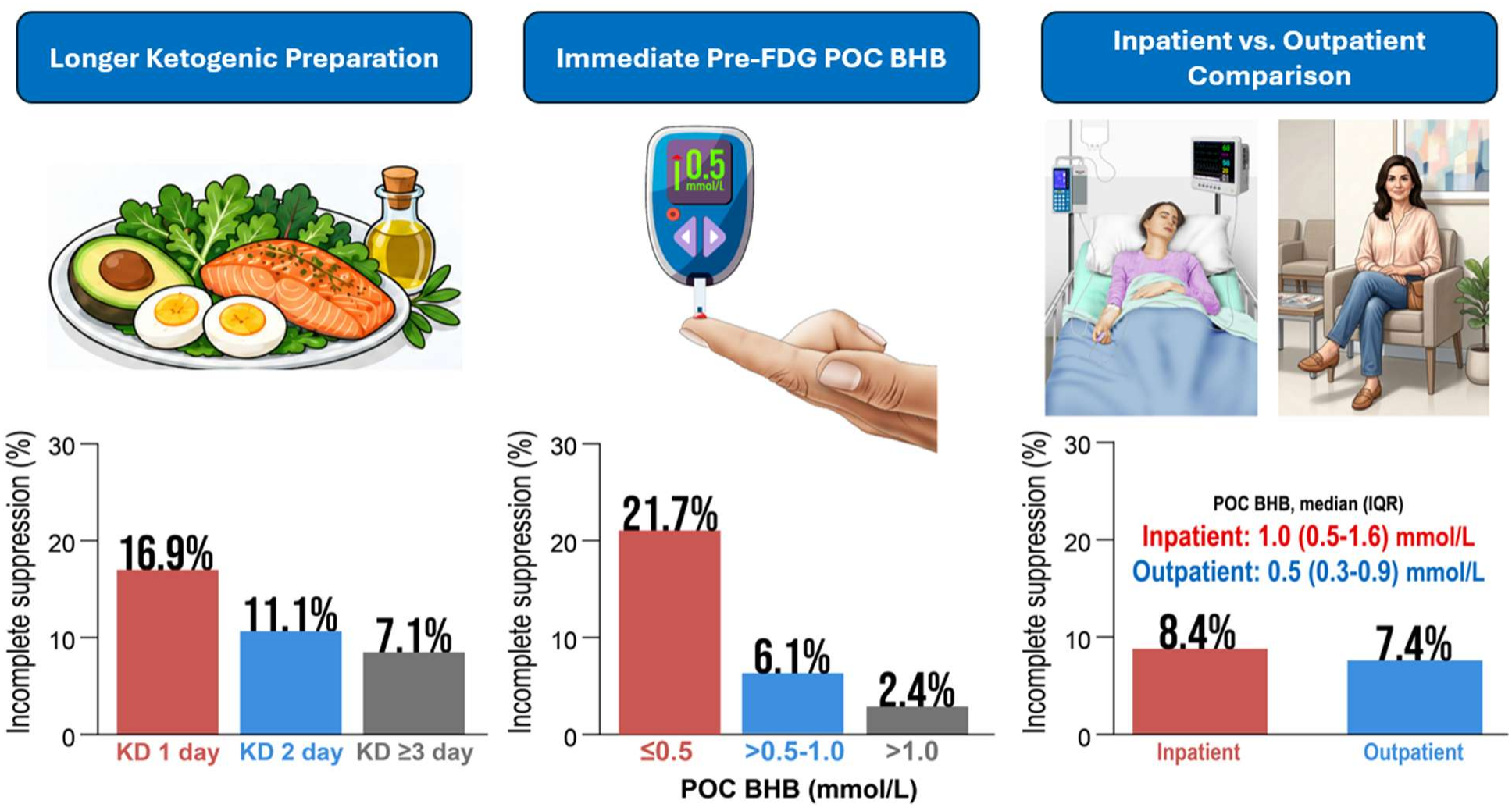

## INTRODUCTION

Accurate interpretation of myocardial [18F] fluorodeoxyglucose (FDG) uptake for suspected inflammatory cardiomyopathy depends on suppression of physiologic myocardial glucose utilization.^1^ Dietary carbohydrate restriction, high-fat intake, and prolonged fasting are used to shift myocardial substrate utilization toward fatty acids and ketones,^2,3^. Despite these strategies, physiologic glucose suppression remains variable and incomplete preparation may produce diffuse or non-specific uptake patterns that can mimic disease or render studies difficult to interpret.^4–6^

Beta-hydroxybutyrate (BHB) provides an objective biochemical marker of the metabolic response to preparation. Prior outpatient work has linked higher BHB concentrations with more reliable myocardial suppression, and longer ketogenic preparation has been proposed as a strategy to improve study quality.^4,7–10^ Whether these relationships translate to hospitalized patients is less certain. Inpatients frequently have acute cardiovascular or systemic illness, more severe ventricular dysfunction, diabetes, medication changes, intravenous fluids that may contain dextrose, and less predictable nutritional intake, all of which could alter myocardial substrate utilization.

In 2022, our inpatient cardiac FDG-PET preparation evolved from a 1-day ketogenic diet (KD) to a longer, more standardized preparation strategy that also incorporated changes in diet composition.^11^ This provided an opportunity to evaluate preparation duration and biochemical ketosis in routine clinical practice. We therefore examined: (1) the association between KD duration and myocardial FDG suppression in hospitalized patients; (2) the relationship between POC and laboratory BHB measures and incomplete suppression; (3) suppression patterns across clinically relevant BHB thresholds and serial BHB changes; and (4) whether adequately prepared inpatients achieve suppression rates comparable with outpatients despite substantial differences in clinical characteristics.

## METHODS

### Study population and analytic cohorts

We retrospectively identified consecutive hospitalized patients who underwent cardiac FDG-PET at the University of Pennsylvania for evaluation or management of known or suspected inflammatory cardiomyopathy from 2015 through September 2026. The primary patient-level analysis included 361 unique patients and used the first inpatient PET scan per patient. Historically, the inpatient protocol used 1 day of KD preparation; beginning in May 2022, preparation was extended to at least 2 days when feasible. The final groups were 1 day (n=172) and ≥2 days (n=189), with the latter comprising 63 patients prepared for 2 days and 126 prepared for ≥3 days.

A scan-level sensitivity analysis included all eligible inpatient scans (n=393) and accounted for repeated examinations within patients using cluster-robust standard errors.

For comparison with ambulatory practice, we used an outpatient undergoing cardiac FDG-PET from April 2021 through June 2025 and meeting prespecified eligibility criteria: KD at least 2 days in duration, no SGLT2 inhibitor use (as this drug can further elevate BHB levels),^12^ and complete baseline clinical data. After excluding patients overlapping with the inpatient comparison cohort, 309 outpatients with valid POC BHB measurements were included. The institutional review board of the University of Pennsylvania approved this observational study.

### Patient preparation

The inpatient dietary protocol evolved during 2022. Before the protocol redesign, patients generally followed a preselected very-low-carbohydrate, moderate-fat, high-protein menu for 24 hours. If fully consumed, the pre-protocol menu provided approximately 856 kcal/day, 1 g carbohydrate, 46 g fat, and 99 g protein. The revised diet, implemented in December 2022, was designed as a modified ketogenic preparation targeting <20 g carbohydrate/day, >70 g fat/day, standard protein intake, and <1200 kcal/day. High-fat foods were incorporated directly into meal selections to reduce variability in fat intake, additional entree choices were introduced, patients were allowed to self-select meals, and a diet-specific oral supplement (200 kcal, 20 g fat, 4 g carbohydrate) was available for patients with inadequate oral intake. Registered dietitian involvement, medication review, and avoidance of dextrose-containing fluids or medications were incorporated when feasible. The revised protocol targeted multi-day preparation, although actual preparation duration varied clinically and was analyzed according to the documented number of KD days. Patients were instructed to fast for at least 12 hours before FDG administration. For patients with diabetes who fasted >12 hours, short-acting insulin and non-basal glucose-lowering medications were generally held according to the clinical preparation protocol, whereas basal insulin could be continued when clinically necessary. Preparation was adapted when required for patient safety. Additional dietary details, macronutrient targets, and sample menus are provided in the Supplementary Methods, Tables S1-S2, and Appendices S1-S3.

### BHB measurements

POC BHB was measured immediately before FDG injection using the Nova StatStrip Xpress system (Nova Biomedical, Waltham, Massachusetts). In hospitalized patients, central-laboratory BHB values were also obtained during KD preparation. The laboratory measurement closest to PET was designated BHB early AM and occurred a median of 5.5 hours before FDG administration (IQR 4.0-7.5 hours). The preceding morning measurement was designated BHB morning prior and occurred a median of 29.4 hours before FDG administration (IQR 27.9-31.2 hours). Delta BHB was calculated as BHB early AM minus BHB morning prior.

For descriptive threshold analyses, POC BHB was categorized as ≤0.5, >0.5-1.0, or >1.0 mmol/L. Delta BHB was categorized as no change/decline (≤0 mmol/L), increase <0.6 mmol/L, or increase ≥0.6 mmol/L; the 0.6-mmol/L threshold approximated the upper quartile of the observed ΔBHB distribution.

### FDG-PET acquisition

Patients were imaged on an Ingenuity TF PET/CT system (Philips Healthcare), Biograph mCT PET/CT system (Siemens Healthineers), or Biograph Vision PET/CT system (Siemens Healthineers). PET imaging was performed approximately 60 minutes after intravenous FDG administration, with low-dose CT for attenuation correction and anatomic localization. Acquisition and reconstruction followed the clinical cardiac inflammation protocol in use at the time of the examination.

### FDG-PET interpretation and study outcomes

All images were interpreted offline by a single experienced physician with expertise in cardiology and nuclear medicine who was blinded to the BHB results. FDG-PET findings were adjudicated into four mutually exclusive categories: negative, positive/pathologic, non-specific, or diffuse. Negative studies had myocardial FDG activity at or below blood-pool activity. Positive/pathologic studies were further adjudicated based on the myocardial FDG uptake pattern in conjunction with available clinical data as either suggestive of active cardiac sarcoidosis or indicative of other pathologic/non-sarcoid myocardial uptake. Uptake suggestive of active cardiac sarcoidosis was characterized by multifocal myocardial FDG uptake involving the septum and at least one additional LV wall and/or the RV free wall, particularly when accompanied by extracardiac FDG uptake suggestive of sarcoidosis. Other pathologic/non-sarcoid uptake included ischemia, recent myocardial infarction, other myocardial inflammation (e.g., acute myocarditis), or post-procedure inflammation. Diffuse uptake represented homogeneous diffuse left-ventricular uptake. Non-specific uptake included heterogeneous uptake or physiologic patterns such as lateral-wall and/or basal-ring uptake without corroborating disease features, as previously described.^4,6^

The primary preparation outcome was incomplete suppression, defined a priori as diffuse plus non-specific myocardial FDG uptake.^4,12^ Secondary outcomes included the four-level FDG interpretation, the components of positive/pathologic uptake, and POC BHB discrimination for incomplete suppression.

### Statistical analysis

Continuous baseline characteristics are reported as mean (SD) and were compared using Welch t tests. Categorical variables were compared using Pearson chi-square or Fisher exact tests as appropriate. Ketone concentrations are reported as median [IQR] and were compared using Mann-Whitney U tests for two groups and Kruskal-Wallis tests for multiple groups. ROC AUCs were calculated to assess the discriminatory performance of BHB for incomplete suppression. In the primary inpatient analysis, 95% confidence intervals were estimated by bootstrap resampling. In the inpatient-outpatient comparison, ROC AUCs for POC BHB were compared using a nonparametric test.

Multivariable logistic regression was used to evaluate the association between inpatient status and incomplete myocardial glucose suppression after adjustment for POC BHB concentration and KD duration (2 vs ≥3 days). Linear and logarithmic functional forms of POC BHB were evaluated, with the final model incorporating ln(1 + BHB) based on lower Akaike and Bayesian information criteria. Predicted probabilities were estimated using marginal standardization to the pooled distribution of KD duration, with pointwise 95% confidence intervals derived using the delta method on the logit scale and back-transformed to the probability scale. An interaction between inpatient status and log-transformed POC BHB was also evaluated.

Patient-level analyses were primary. For repeated-scan analyses, logistic regression with patient-clustered robust standard errors was used. Two-sided P<0.05 was considered statistically significant. Analyses were performed using Stata version 16.1.

## RESULTS

### Inpatient cohort and baseline characteristics

The primary cohort included 361 hospitalized patients: 172 (47.6%) prepared with a 1-day KD, 63 (17.5%) with a 2-day KD, and 126 (34.9%) with a KD of ≥3 days. Mean age was 56.9+/-12.9 years, 33.2% were women, and mean LVEF was 40.7+/-17.7%. Baseline characteristics are shown in Table 1. Compared with the 1-day group, patients prepared for ≥2 days were less often women (28.0% vs 39.0%; P=0.028), more frequently had heart failure (75.1% vs 65.1%; P=0.037) and coronary artery disease (20.6% vs 10.5%; P=0.008), and less frequently had hypertension (48.7% vs 63.4%; P=0.005). Other major baseline characteristics, including biopsy-confirmed cardiac/extracardiac sarcoidosis and utilization of immunosuppression, were similar.

**Table 1.** Baseline Characteristics by Ketogenic Diet Duration.

| **Characteristic** | **Overall (N=361)** | **1-day KD (N=172)** | **≥2-day KD (N=189)** | **P value** |
|---|---|---|---|---|
| Age, years | 56.9 (12.9) | 55.6 (11.9) | 58.1 (13.6) | 0.060 |
| Weight, kg | 89.4 (24.1) | 90.0 (25.2) | 88.9 (23.2) | 0.681 |
| BMI, kg/m2 | 29.4 (7.1) | 29.8 (7.3) | 29.0 (7.0) | 0.276 |
| Female sex | 120 (33.2%) | 67 (39.0%) | 53 (28.0%) | 0.028 |
| Race |  |  |  | 0.753 |
| Black | 149 (41.3%) | 74 (43.0%) | 75 (39.7%) |  |
| Other | 48 (13.3%) | 21 (12.2%) | 27 (14.3%) |  |
| White | 164 (45.4%) | 77 (44.8%) | 87 (46.0%) |  |
| KD duration |  |  |  |  |
| 1 day | 172 (47.6%) | 172 (100.0%) | 0 (0.0%) |  |
| 2 days | 63 (17.5%) | 0 (0.0%) | 63 (33.3%) |  |
| ≥3 days | 126 (34.9%) | 0 (0.0%) | 126 (66.7%) |  |
| Biopsy-confirmed cardiac/extracardiac sarcoidosis | 87 (24.1%) | 47 (27.3%) | 40 (21.2%) | 0.172 |
| Immunosuppression | 62 (17.2%) | 24 (14.0%) | 38 (20.1%) | 0.122 |
| LVEF, % | 40.7 (17.7) | 39.4 (18.7) | 41.9 (16.7) | 0.174 |
| Congestive heart failure | 254 (70.4%) | 112 (65.1%) | 142 (75.1%) | 0.037 |
| Diabetes mellitus | 110 (30.5%) | 54 (31.4%) | 56 (29.6%) | 0.716 |
| Hypertension | 201 (55.7%) | 109 (63.4%) | 92 (48.7%) | 0.005 |
| CAD | 57 (15.8%) | 18 (10.5%) | 39 (20.6%) | 0.008 |
| Creatinine, mg/dL | 1.3 (1.2) | 1.3 (0.7) | 1.4 (1.5) | 0.337 |
| POC glucose, mg/dL | 95.8 (30.7) | 94.7 (27.9) | 96.8 (33.0) | 0.525 |

*Values are mean (SD) or n (%). P values compare 1-day versus ≥2-day KD groups. Continuous variables were compared using Welch t tests; categorical variables used Pearson chi-square or Fisher exact tests as appropriate. KD = ketogenic diet; LVEF = left ventricular ejection fraction; CAD = coronary artery disease; POC = point-of-care.*

### KD duration and myocardial FDG interpretation

Incomplete suppression was significantly lower with ≥2 days versus 1 day of KD preparation (8.5% [16/189] vs 16.9% [29/172]; Fisher P=0.017) (Figure 1). This reduction reflected decreases in both non-specific uptake (9.9% to 4.8%) and diffuse uptake (7.0% to 3.7%). Negative reads were numerically more frequent with ≥2 days of preparation (73.5% vs 66.3%; P=0.137), whereas the proportion of positive/pathologic studies was similar (18.0% vs 16.9%; P=0.783). Detailed components of positive/pathologic uptake are provided in Supplementary Table S3, with probable causes of other pathologic uptake summarized in Supplementary Table S4.

**Figure 1.**
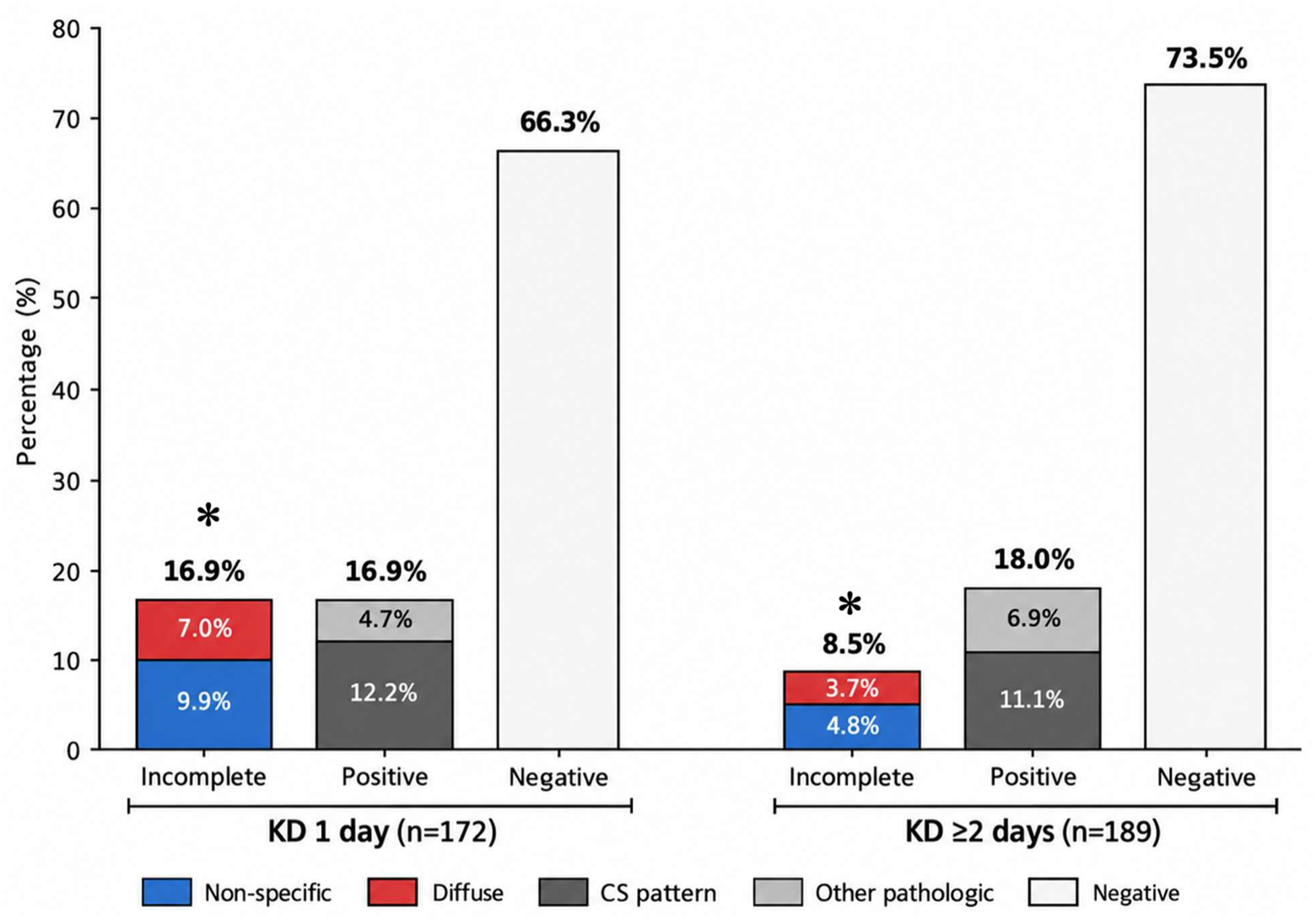
FDG-PET interpretation patterns by inpatient ketogenic diet duration. Incomplete suppression was defined as non-specific plus diffuse uptake; positive/pathologic uptake comprised CS-pattern and other pathologic patterns. Incomplete suppression was lower with KD ≥2 days than with KD 1 day (8.5% vs 16.9%, P=0.017). Positive/pathologic (18.0% vs 16.9%, P=0.783) and negative reads (73.5% vs 66.3%, P=0.137) did not differ significantly. *P<0.05 for KD 1 day versus KD ≥2 days.

When KD duration was examined as 1 day, 2 days, and ≥3 days, incomplete suppression declined progressively from 16.9% to 11.1% to 7.1% (overall P=0.040) (Figure 2A). Diffuse uptake decreased from 7.0% to 6.3% to 2.4%, whereas non-specific uptake decreased from 9.9% to 4.8% and remained 4.8% with ≥3 days of preparation. The pairwise difference was significant for 1 day versus ≥3 days (P=0.014) but not for 1 day versus 2 days or 2 days versus ≥3 days.

**Figure 2.**
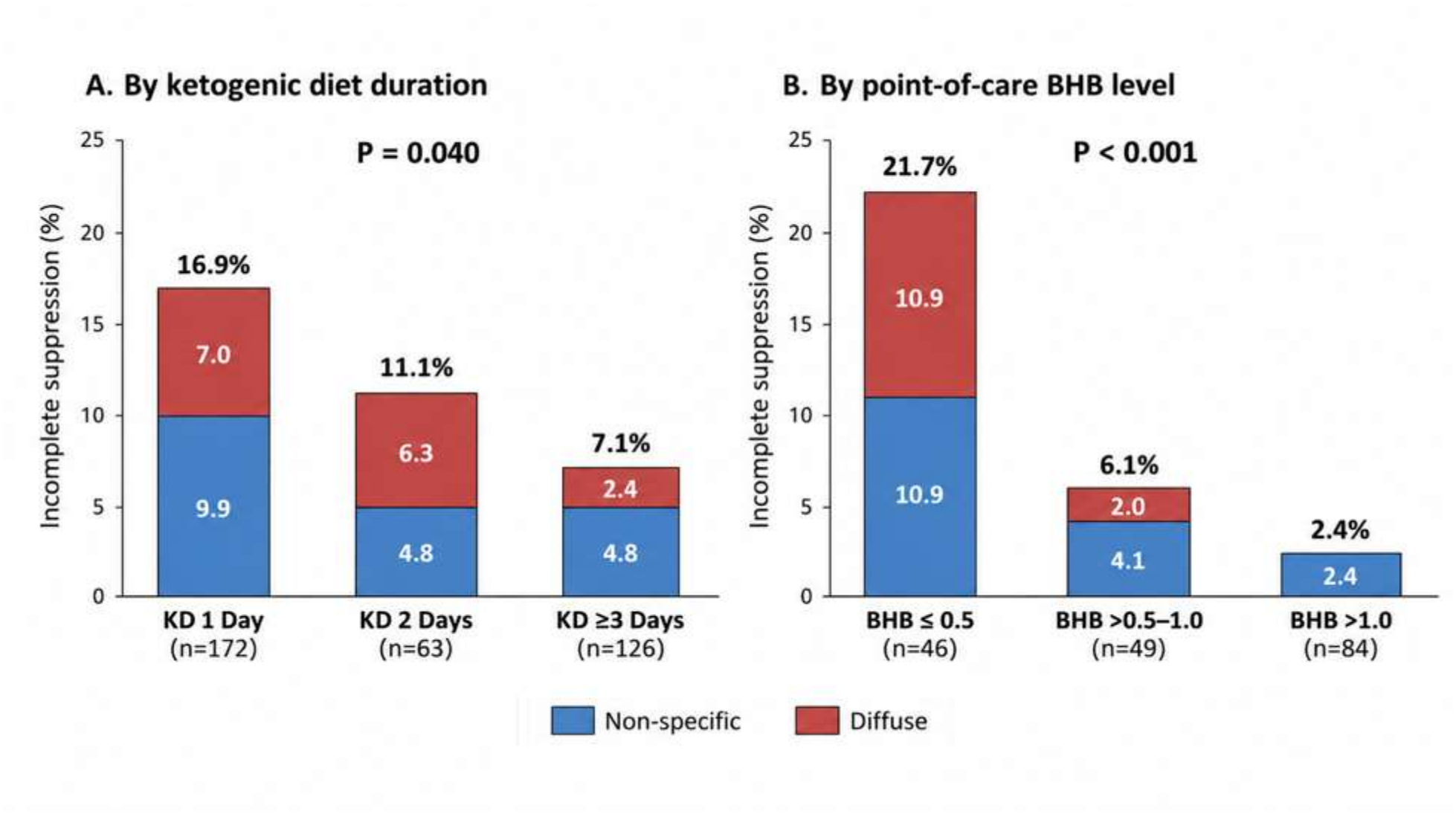
Patterns of incomplete myocardial suppression by KD duration and POC BHB. **A)** Incomplete suppression declined across KD 1 day, 2 days, and ≥3 days (16.9%, 11.1%, and 7.1%; P=0.040). **B)** Among patients prepared for ≥2 days with available POC BHB (n=179), incomplete suppression declined across BHB ≤0.5, >0.5–1.0, and >1.0 mmol/L (21.7%, 6.1%, and 2.4%, respectively; P<0.001). No diffuse uptake occurred at BHB >1.0 mmol/L.

The scan-level sensitivity analysis yielded similar results. Incomplete suppression occurred in 19.2% of 1-day scans (35/182) and 9.0% of ≥2-day scans (19/211); after accounting for repeated scans, ≥2 days of KD was associated with lower odds of incomplete suppression (OR 0.42, 95% CI 0.21-0.81; P=0.010).

### POC BHB and myocardial suppression

POC BHB was available in 195 first inpatient scans. Median POC BHB differed across FDG interpretation categories (Kruskal-Wallis P<0.001): 0.90 [0.60-1.60] mmol/L in negative studies (n=143), 1.15 [0.60-1.60] mmol/L in positive/pathologic studies (n=36), 0.30 [0.10-0.67] mmol/L in non-specific studies (n=10), and 0.35 [0.15-0.48] mmol/L in diffuse studies (n=6) (Figure 3). Both non-specific and diffuse uptake were associated with similarly low POC BHB concentrations, supporting their classification as patterns of incomplete myocardial suppression and consistent with our a priori hypothesis.

**Figure 3.**
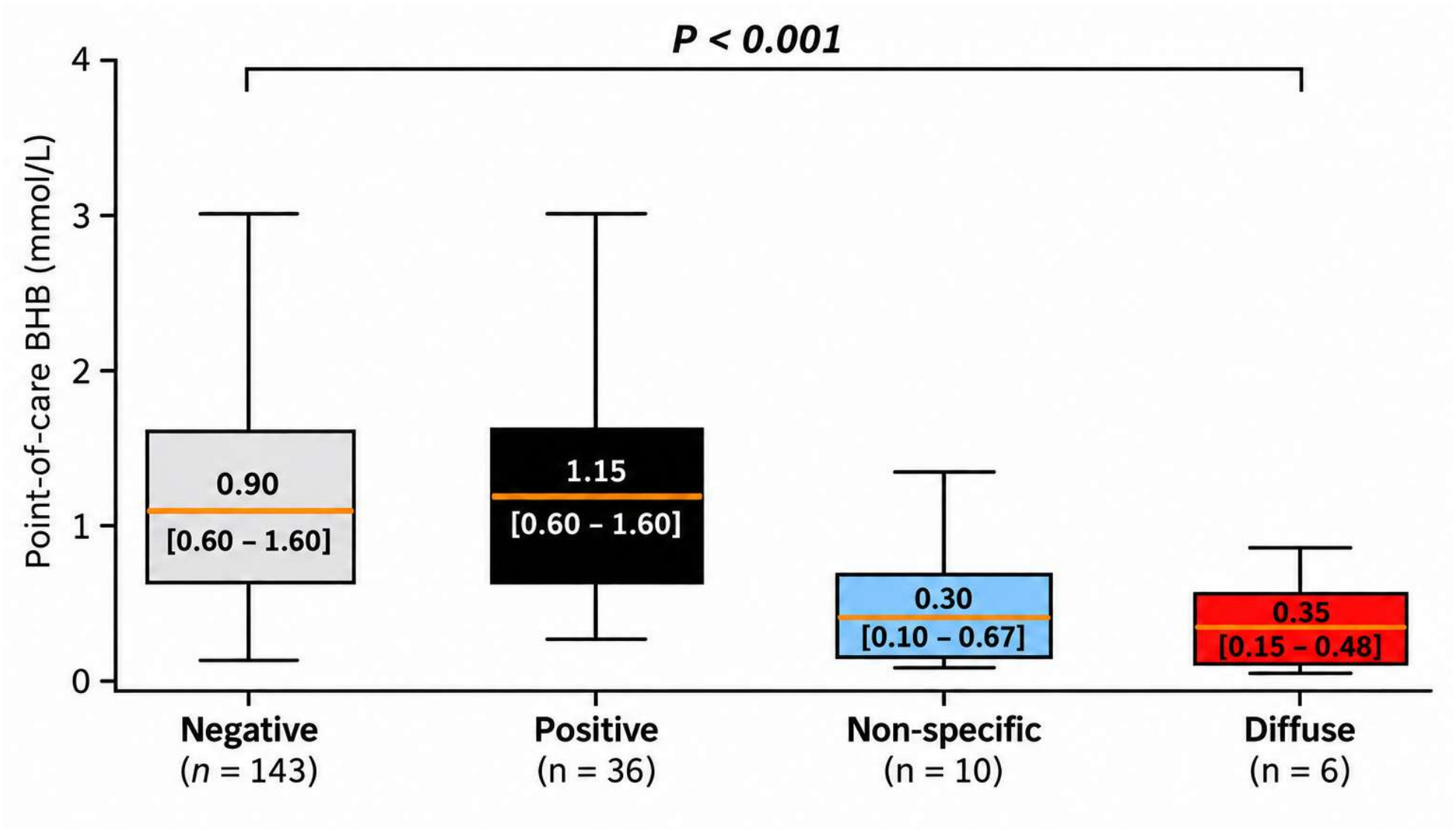
Point-of-care BHB according to FDG-PET interpretation. Patients with POC BHB available (n=195). Median [IQR] POC BHB was 0.90 [0.60-1.60] mmol/L for negative studies (n=143), 1.15 [0.60-1.60] mmol/L for positive/pathologic studies (n=36), 0.30 [0.10-0.67] mmol/L for non-specific studies (n=10), and 0.35 [0.15-0.48] mmol/L for diffuse studies (n=6); Kruskal-Wallis P<0.001.

Accordingly, when these two patterns were combined as the prespecified incomplete-suppression outcome, POC BHB was substantially lower in patients with incomplete versus adequate suppression (0.35 [0.10–0.62] vs 1.00 [0.60–1.60] mmol/L; P<0.001) (Table 2). In contrast, earlier laboratory BHB measurements were less strongly associated with suppression status. BHB early AM was 0.57 [0.26–0.95] versus 0.75 [0.46–1.36] mmol/L (P=0.072), BHB morning prior was 0.33 [0.19–0.43] versus 0.46 [0.23–0.87] mmol/L (P=0.177), and ΔBHB was 0.27 [−0.04–0.47] versus 0.29 [0.07–0.58] mmol/L (P=0.341) in patients with incomplete versus adequate suppression, respectively. Consistent with these findings, POC BHB demonstrated the strongest discrimination for incomplete suppression (AUC 0.814, 95% CI 0.687–0.923), compared with BHB early AM (AUC 0.651, 95% CI 0.479–0.806), BHB morning prior (AUC 0.618, 95% CI 0.437–0.784), and ΔBHB (AUC 0.591, 95% CI 0.406–0.783).

**Table 2.** Ketone Measures According to Myocardial Suppression Outcome.

| **Ketone metric** | **Time before FDG** | **n** | **Adequate suppression median [IQR]** | **n** | **Incomplete suppression median [IQR]** | **P value** | **ROC AUC [95% CI]** |
|---|---|---|---|---|---|---|---|
| POC BHB, mmol/L | Immediately pre-FDG | 179 | 1.00 [0.60-1.60] | 16 | 0.35 [0.10-0.62] | <0.001 | 0.814 [0.687-0.923] |
| BHB early AM, mmol/L | 5.5 h | 154 | 0.75 [0.46-1.36] | 13 | 0.57 [0.26-0.95] | 0.072 | 0.651 [0.479-0.806] |
| BHB morning prior, mmol/L | 29.4 h | 146 | 0.46 [0.23-0.87] | 12 | 0.33 [0.19-0.43] | 0.177 | 0.618 [0.437-0.784] |
| Delta BHB, mmol/L | Early AM - morning prior | 136 | 0.29 [0.07-0.58] | 10 | 0.27 [-0.04-0.47] | 0.341 | 0.591 [0.406-0.783] |

*Values are median [IQR]. Incomplete suppression was defined as diffuse or non-specific myocardial FDG uptake. Delta BHB = BHB early AM minus BHB morning prior. Mann-Whitney U tests were used for group comparisons. ROC AUC values were calculated with lower BHB predicting incomplete suppression; 95% CIs were estimated by bootstrap resampling.*

Among first inpatient scans from patients prepared for ≥2 days with available POC BHB, incomplete suppression declined markedly across POC BHB groups: 21.7% at ≤0.5 mmol/L (10/46), 6.1% at >0.5–1.0 mmol/L (3/49), and 2.4% at >1.0 mmol/L (2/84) (Figure 2B). No diffuse uptake occurred when POC BHB was >1.0 mmol/L; the two remaining incomplete studies in that group were non-specific.

### Serial BHB change

Paired BHB early AM and BHB morning prior values were available in 146 patients. Incomplete suppression occurred in 13.8% of patients with no BHB increase or a decline (4/29), 7.1% of those with an increase <0.6 mmol/L (6/84), and 0% of those with an increase ≥0.6 mmol/L (0/33) (Figure 4). Although this graded pattern did not reach conventional statistical significance (P=0.099), no patient with a Delta BHB increase ≥0.6 mmol/L had diffuse or non-specific myocardial uptake.

**Figure 4.**
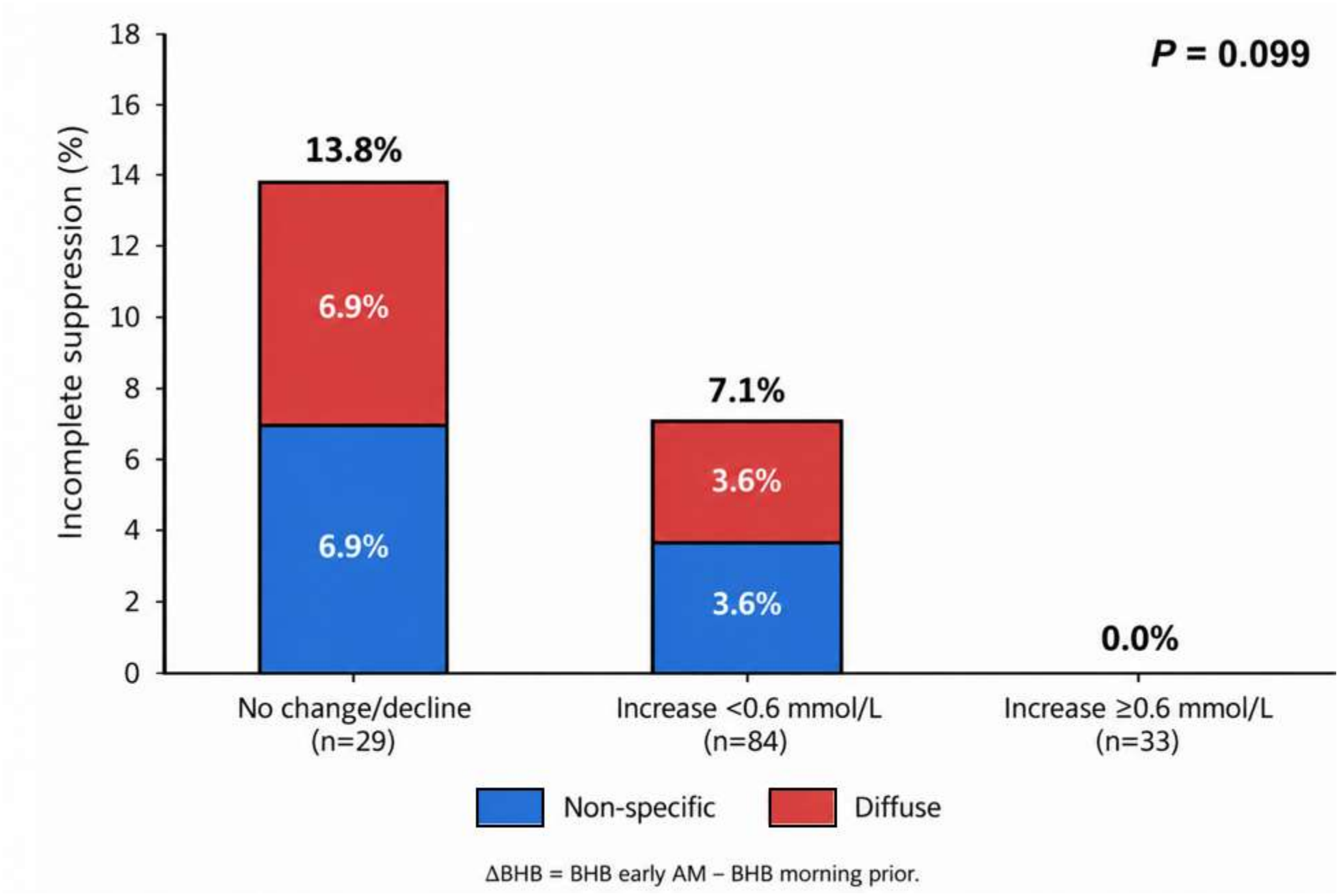
Incomplete suppression according to Delta BHB. Delta BHB was defined as BHB early AM minus BHB morning prior. Among 146 patients with paired values, incomplete suppression was 13.8% with no change/decline, 7.1% with an increase <0.6 mmol/L, and 0% with an increase ≥0.6 mmol/L (P=0.099).

### Inpatients versus outpatients

The inpatient comparison cohort included 179 patients with KD ≥2 days and POC BHB; the outpatient cohort included 309 unique examinations. Inpatients had significantly higher POC BHB than outpatients (1.0 [0.5–1.6] vs 0.5 [0.3–0.9] mmol/L; P<0.0001) (Figure 5A). Inpatients also had a higher prevalence of heart failure (76.5% vs 45.3%) and diabetes (29.1% vs 15.2%) and lower LVEF (42.0 ± 16.6% vs 51.6 ± 13.2%), whereas outpatients more often had biopsy-confirmed sarcoidosis and were receiving immunosuppression (Table 3).

**Figure 5.**
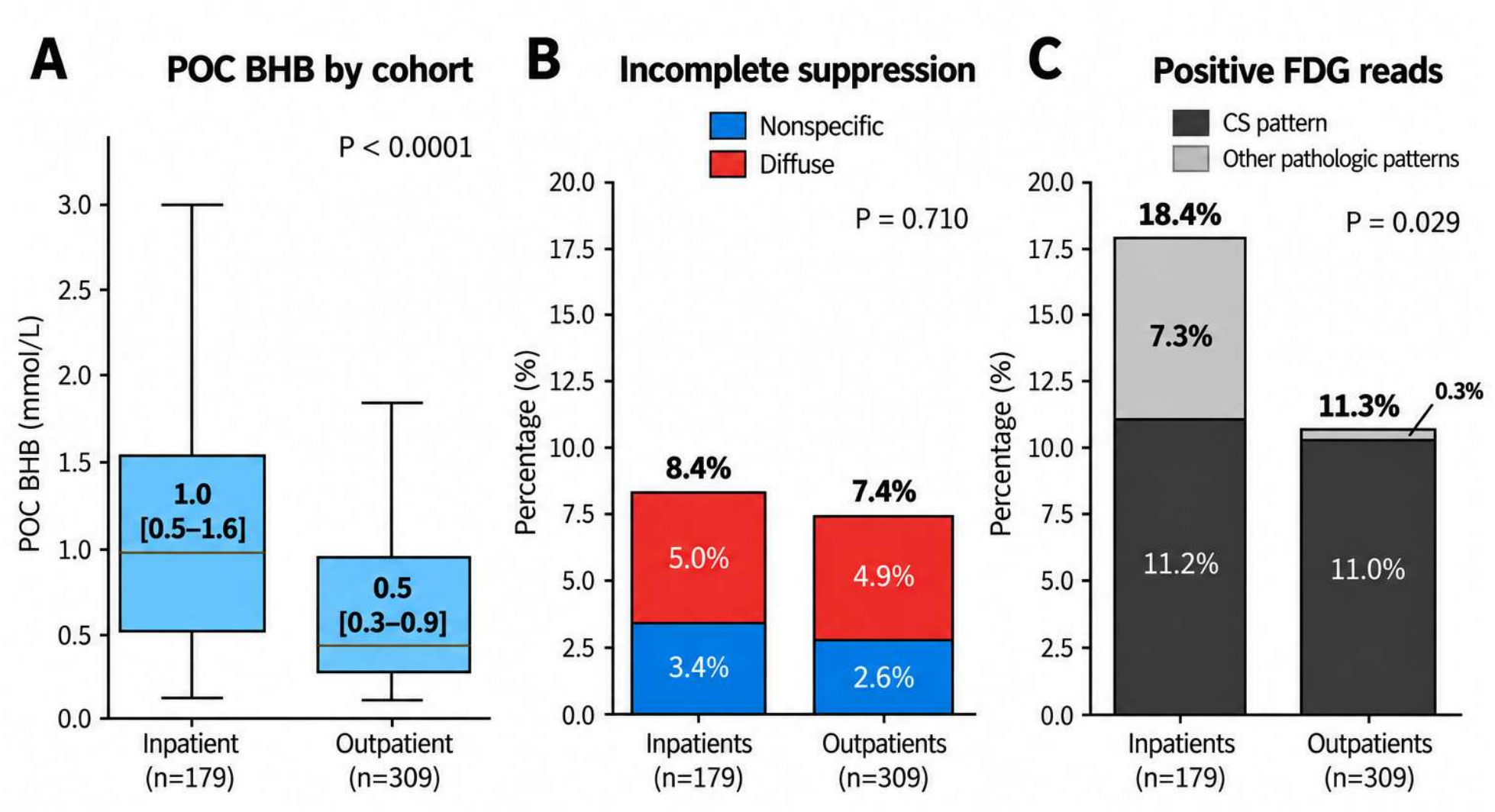
FDG-PET interpretation and ketosis in inpatients versus outpatients. **A)** Median POC BHB was higher in inpatients than outpatients (1.0 [0.5-1.6] vs 0.5 [0.3-0.9] mmol/L; P<0.0001). **B)** Incomplete suppression was similar in inpatients and outpatients (8.4% vs 7.4%; P=0.710). **C)** Positive/pathologic reads were more frequent in inpatients (18.4% vs 11.3%; P=0.029), driven by other pathologic patterns (7.3% vs 0.3%) rather than CS-pattern uptake (11.2% vs 11.0%).

**Table 3.** Baseline Characteristics of Inpatient and Outpatient Cohorts.

| **Characteristic** | **Inpatient KD ≥2 days (N=179)** | **Outpatient (N=309)** | **P value** |
|---|---|---|---|
| Age, years | 58.3 (13.0) | 60.3 (10.5) | 0.080 |
| Weight, kg | 89.1 (23.4) | 89.7 (21.5) | 0.767 |
| BMI, kg/m2 | 29.1 (7.0) | 30.0 (6.7) | 0.182 |
| Female sex | 51 (28.5%) | 124 (40.1%) | 0.010 |
| Race |  |  | <0.001 |
| Black | 69 (38.5%) | 77 (24.9%) |  |
| Other | 27 (15.1%) | 31 (10.0%) |  |
| White | 83 (46.4%) | 201 (65.0%) |  |
| KD duration |  |  | <0.001 |
| 2 days | 60 (33.5%) | 23 (7.4%) |  |
| ≥3 days | 119 (66.5%) | 286 (92.6%) |  |
| Biopsy-confirmed cardiac/extracardiac sarcoidosis | 34 (19.0%) | 144 (46.6%) | <0.001 |
| Immunosuppression | 37 (20.7%) | 134 (43.4%) | <0.001 |
| LVEF, % | 42.0 (16.6) | 51.6 (13.2) | <0.001 |
| Congestive heart failure | 137 (76.5%) | 140 (45.3%) | <0.001 |
| Diabetes mellitus | 52 (29.1%) | 47 (15.2%) | <0.001 |
| Hypertension | 87 (48.6%) | 144 (46.6%) | 0.670 |
| CAD | 38 (21.2%) | 50 (16.2%) | 0.162 |
| Creatinine, mg/dL | 1.4 (1.5) | 1.1 (0.7) | 0.009 |
| POC glucose, mg/dL | 97.1 (33.6) | 90.1 (19.8) | 0.012 |

*Values are mean (SD) or n (%). Continuous variables were compared using Welch t tests; categorical variables using Pearson chi-square or Fisher exact tests when appropriate. Race was analyzed as Black, White, or Other. KD = ketogenic diet; LVEF = left ventricular ejection fraction; CAD = coronary artery disease; POC = point-of-care.*

Despite greater clinical acuity and higher ketone levels, incomplete suppression was similar in inpatients and outpatients (8.4% vs 7.4%; P=0.710) (Figure 5B). The discriminatory performance of POC BHB for incomplete myocardial suppression did not differ significantly between inpatients (AUC, 0.815; 95% CI, 0.688–0.943) and outpatients (AUC, 0.782; 95% CI, 0.675–0.890; P=0.698; Figure 6A). After adjustment for log-transformed POC BHB and KD duration, inpatient status was associated with higher odds of incomplete suppression (OR, 2.63; 95% CI, 1.18–5.86; P=0.018). There was no significant interaction between inpatient status and log-transformed POC BHB (P=0.736). Model-predicted probabilities of adequate myocardial glucose suppression were lower in inpatients at comparable POC BHB concentrations, with progressively smaller differences at higher BHB concentrations (Figure 6B and Supplementary Table S5).

**Figure 6.**
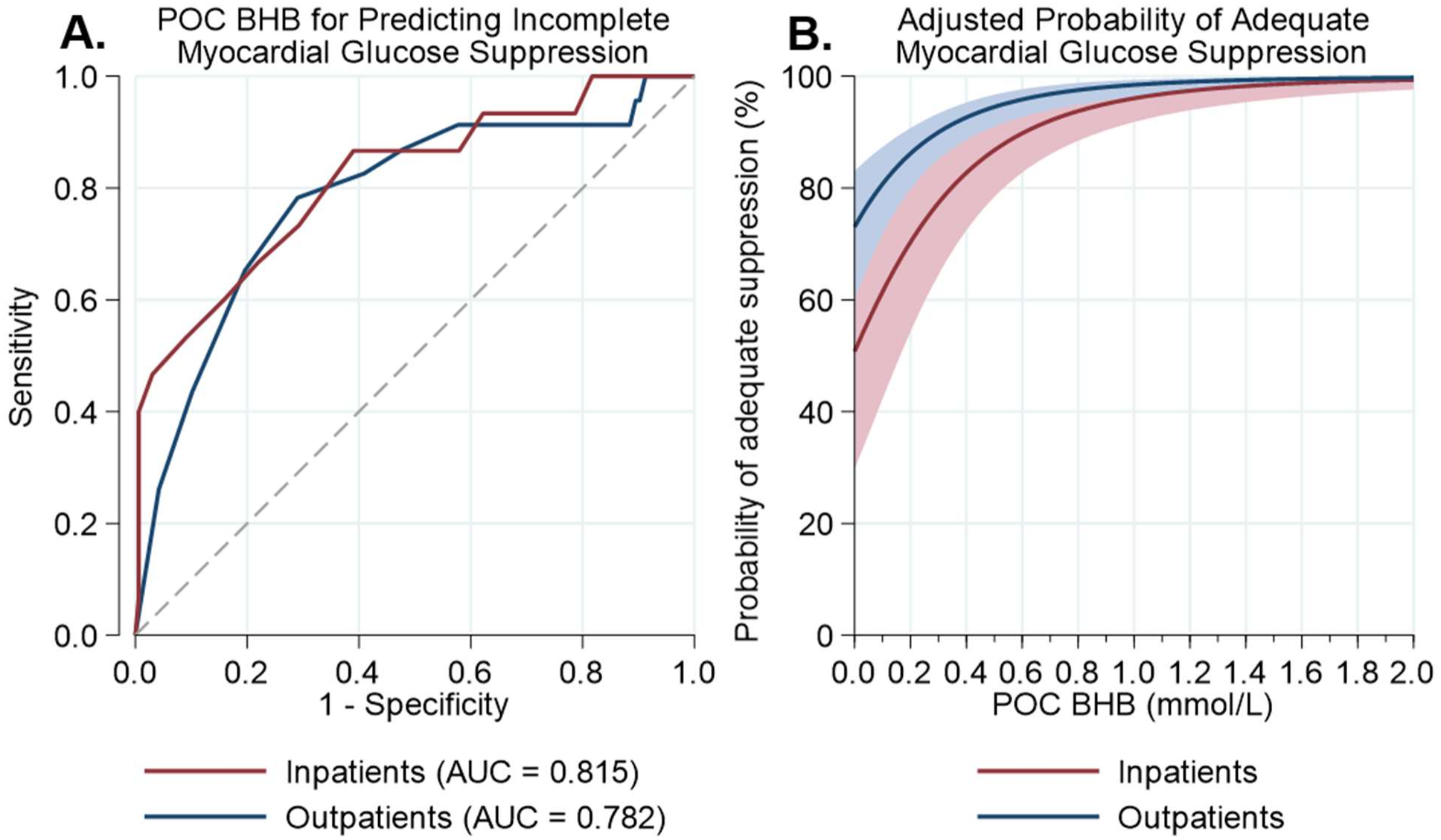
Discriminatory Performance of POC BHB and Its Relationship With Myocardial Glucose Suppression in Inpatients and Outpatients. **A)** Receiver operating characteristic curves demonstrating the discriminatory performance of POC BHB for incomplete myocardial glucose suppression in inpatients and outpatients (AUC, 0.815 vs 0.782; P=0.698). **B)** Adjusted probability of adequate myocardial glucose suppression as a function of POC BHB concentration, derived from a multivariable logistic regression model incorporating log-transformed POC BHB [ln(1 + BHB)], inpatient status, and ketogenic diet duration (2 vs ≥3 days). Predicted probabilities were standardized to the pooled distribution of ketogenic diet duration. Shaded areas represent pointwise 95% confidence intervals derived using a logit transformation. AUC = area under the receiver operating characteristic curve.

Positive/pathologic FDG interpretations were more frequent in inpatients (18.4% vs 11.3%; P=0.029) (Figure 5C), but the difference was driven by other pathologic/non-sarcoid uptake (7.3% vs 0.3%; P<0.001); the prevalence of uptake suggestive of active cardiac sarcoidosis was nearly identical (11.2% vs 11.0%; P=0.945). The overall four-level FDG distribution did not differ significantly between cohorts (P=0.152). Detailed pathologic FDG interpretation comparisons are provided in Supplementary Table S6, and probable causes of other pathologic uptake are summarized in Supplementary Table S7.

## DISCUSSION

In this large single-center inpatient experience, longer and more standardized ketogenic preparation and biochemical ketosis immediately before FDG administration were associated with more reliable myocardial suppression. The primary (patient-level) analysis showed an approximately 50% relative reduction in incomplete suppression with ≥2 days compared with 1 day of KD preparation (16.9% to 8.5%). The graded decline in incomplete suppression across 1, 2, and ≥3 days of preparation is consistent with prior work in outpatients demonstrating superior myocardial suppression with prolonged ketogenic preparation compared with shorter dietary regimens or fasting alone.^4,13^ Although the principal change in the 2022 institutional protocol was the extension of ketogenic diet preparation, dietary composition was also revised and may have contributed to the observed improvement.

In hospitalized patients, prolonging dietary preparation must be balanced against the pressing need for timely diagnosis and discharge. Nevertheless, shorter preparation may increase the frequency of equivocal or nondiagnostic examinations, the need for repeat imaging, and the risk of mistaking residual physiologic myocardial uptake for inflammation. Although repeat testing and length of stay were not directly measured, initiating KD preparation early while other inpatient evaluations proceed may help minimize delays.

The BHB findings further support the association between biochemical ketosis and successful suppression.^4,9^ POC BHB immediately before FDG injection showed the strongest discrimination among the ketone measures evaluated (AUC 0.814, 95% CI 0.687–0.923). Incomplete suppression occurred in 21.7% of patients with POC BHB ≤0.5 mmol/L, decreased to 6.1% at >0.5-1.0 mmol/L, and was uncommon above 1.0 mmol/L (2.4%). Patients with positive/pathologic studies had BHB values similar to those with negative studies, consistent with successful suppression of physiologic myocardial FDG uptake in these groups.

Serial ketone dynamics were less informative than the immediate pre-injection value. Earlier BHB measurements and Delta BHB were not statistically associated with suppression status, although no patient with a Delta BHB increase ≥0.6 mmol/L had incomplete suppression. The wide variation in serial BHB change and the relatively small number of incomplete suppression cases likely limited statistical power.

The inpatient-outpatient comparison provides additional reassurance regarding the effectiveness of extended preparation in hospitalized patients. As expected, inpatients had a greater prevalence of heart failure and diabetes, lower LVEF, and worse renal function, yet their incomplete suppression rate was comparable to that of outpatients after extended preparation. Inpatients achieved approximately twice the median POC BHB concentration, suggesting that controlled inpatient dietary preparation can produce robust ketosis even in clinically complex patients. Although the discriminatory performance of POC BHB did not differ significantly between cohorts, inpatient status was associated with higher odds of incomplete suppression after adjustment for POC BHB and KD duration. Model-based estimates demonstrated a lower probability of adequate myocardial glucose suppression in inpatients at comparable BHB concentrations, with progressively smaller differences at higher BHB levels. These findings raise the possibility that hospitalized patients may require greater endogenous ketosis to achieve comparable myocardial glucose suppression, potentially reflecting alterations in myocardial substrate utilization associated with acute illness and greater cardiovascular disease burden. The higher frequency of positive/pathologic reads in inpatients reflected a greater proportion of non-sarcoid pathologic cases, including acute ischemic, inflammatory, or procedural myocardial injury, rather than a higher rate of detection of active CS.

These findings have practical implications for cardiac inflammation imaging. First, a 1-day KD appears less effective in hospitalized patients than preparation lasting ≥2 days. Second, POC BHB measured immediately before FDG injection provides an objective quality-control marker and may identify patients at higher risk for incomplete suppression. Third, low BHB does not necessarily indicate failed preparation, and high BHB does not guarantee complete suppression of physiologic myocardial FDG uptake. Neither ketosis nor adequate suppression establishes active cardiac sarcoidosis as the cause of pathologic uptake. BHB levels and myocardial FDG uptake patterns should therefore be interpreted in the context of the clinical presentation, incorporating ancillary laboratory results, myocardial perfusion imaging, and CMR findings when available.

Several limitations should be acknowledged. First, this was a retrospective, single-center study, and KD duration was not randomized. Second, the 2022 protocol transition involved not only extension of KD duration but also changes in diet composition. Third, POC and laboratory BHB measurements were not available in all patients, and BHB availability was greater after the protocol transition. The adjusted inpatient-outpatient comparison was limited by the relatively small number of incomplete suppression events, potential residual confounding, and imperfect model calibration. Finally, the threshold analyses require validation in additional cohorts before POC BHB is used as a stand-alone criterion to proceed with or postpone imaging.

## CONCLUSION

In hospitalized patients undergoing FDG-PET for myocardial inflammation imaging, a multi-day, more standardized ketogenic preparation was associated with lower rates of incomplete myocardial suppression. POC BHB immediately before FDG administration was the most informative ketone measure and may help discriminate adequate from incomplete suppression. With extended preparation, hospitalized patients achieved suppression rates comparable with outpatients despite greater clinical complexity. These findings support standardized multi-day ketogenic preparation and immediate pre-injection POC BHB assessment as complementary strategies to improve the reliability of inpatient cardiac FDG-PET.

## Data Availability

The data supporting the findings of this study are available from the corresponding author upon reasonable request, subject to institutional approval and applicable patient privacy and confidentiality requirements.

## ACKNOWLEDGMENTS & DISCLOSURES

NOVA Biomedical provided the β-Ketone meter and strips for the study.

S.S. receives research support from the National Heart, Lung, and Blood Institute (K23HL161348 and 1R03HL180898-01), American Academy of CME, American Heart Association (#935275, 26BCDA1622696), Foundation for Sarcoidosis Research, and the Robert A. Winn Foundation Excellence in Clinical Trials. He consults for AstraZeneca and BridgeBio Pharma.

No other potential conflicts of interest relevant to this article exist.

The authors used ChatGPT (OpenAI) for grammar correction, spelling check, and to improve the overall readability of the manuscript.

## Notes

### Clinical Trial

N/A

### Author Declarations

The institutional review board of the University of Pennsylvania approved this observational study.

